# Limited Predictive Value of α-Synuclein Seed Amplification Assay Time-to-Threshold for Cognitive Decline in Parkinson’s Disease

**DOI:** 10.64898/2026.11.29.26369232

**Authors:** Mahsa Zeynali, Bin Xiao, Adeline Su Lin Ng, Jing Han Ng, Siyu Zhang, George Wai Mun Ng, Louis CS Tan, Eng-King Tan, Seyed Ehsan Saffari, Xiao Deng

## Abstract

**Background:** Cognitive decline (CD) is a major source of disability in Parkinson disease (PD). Whether time to threshold (TTT) in the cerebrospinal fluid (CSF) α-synuclein seed amplification assay (αSyn-SAA) predicts CD remains uncertain. This study assessed its association with CD and incremental predictive value beyond CSF biomarkers.

**Methods:** This longitudinal cohort study used data from the Parkinson’s Progression Markers Initiative (PPMI), including demographics and baseline CSF biomarkers: αSyn-SAA TTT, amyloid-β1–42, total tau, phosphorylated tau 181, and α-synuclein. First, Cox proportional hazards models assessed whether fast baseline TTT was associated with incident CD (MoCA≤ 21). Second, support vector machine (SVM) classifiers predicted CD, defined as a MoCA slope ≤ −1 point/year, from TTT alone, CSF biomarkers alone, and CSF biomarkers plus TTT.

**Results:** In the Cox proportional hazards analysis, the association between fast TTT and CD was attenuated in the expanded PPMI cohort (n=1026 vs 824 previously), with the hazard ratio (HR) decreasing from 2.36 (p<0.0001) to 1.44 (p=0.04). In a subset of 336 PD patients, TTT alone showed limited predictive power for CD (ROC-AUC: 0.568), whereas the CSF biomarker panel achieved robust discrimination (ROC-AUC: 0.82). Adding TTT yielded negligible improvement (ROC-AUC:0.83; mean ROC-AUC gain:0.010), with minimal contribution in permutation-based feature importance (mean ROC-AUC drop:0.0117 upon permutation).

**Conclusions:** Baseline αSyn-SAA TTT demonstrated limited standalone and additive predictive value for CD in PD, suggesting that TTT may be more informative in other clinical contexts than in cognitive prognostication alone, and that a purely biofluid-based prognostic model in PD is feasible.

**Key Messages:** *What is already known on this topic:* Previous studies have reported conflicting findings on whether cerebrospinal fluid α-synuclein seed amplification assay (αSyn-SAA) time-to-threshold (TTT) predicts cognitive decline in Parkinson’s disease (PD).

*What this study adds:* In an expanded PPMI cohort, the association between fast TTT and cognitive decline was weaker than previously reported. TTT showed limited predictive value alone (ROC-AUC 0.57) and added minimal benefit to a four-biomarker CSF panel (ROC-AUC 0.82 vs 0.83).

*How this study might affect research, practice or policy:* These findings suggest that TTT should not yet be used for cognitive prognostication in PD without further validation, while a CSF biomarker panel may offer a promising approach for risk stratification and clinical trial selection.

## Introduction

Cognitive decline (CD) is one of the most common and significant non-motor symptoms of Parkinson disease (PD)^1^ ^2^ affecting up to 83% of patients over the disease course ^3^ ^4^. Its presence is associated with reduced quality of life, increased caregiver burden, and higher rates of institutionalization and mortality ^5^ ^6^. It is crucial to develop an accurate tool to predict CD so that medical resources can be allocated more effectively, enabling earlier intervention and more frequent follow-up to delay or prevent progression to PD dementia. The ability to predict which patients will develop CD remains challenging ^7^ ^8^.

Traditional cerebrospinal fluid (CSF) biomarkers, including Amyloid-β1–42 (Aβ42), total tau (t-tau), phosphorylated tau 181 (p-tau181), and Alpha-synuclein (α-syn), have been reported to be significantly associated with CD ^7^ ^9^. Recent advances in α-syn seed amplification assay (αSyn-SAA) technology have enabled the detection of misfolded α-syn aggregates in CSF with high diagnostic sensitivity for PD ^10^ ^11^. Beyond binary seeding status, quantitative kinetic parameters derived from the assay have been proposed as potential indicators of α-syn seeding burden and disease severity ^12^. The association between αSyn-SAA kinetic parameters and critical clinical outcomes in PD remains controversial. Several studies have demonstrated that more prominent seeding kinetic profiles, reflected by shorter lag phases, higher maximum fluorescence, and greater area under the curve, are associated with cognitive impairment in PD cross-sectionally and longitudinally ^13^ ^14^. Orrú et al. reported that fast baseline CSF αSyn-SAA Time to Threshold (TTT) was significantly associated with CD (defined as Montreal Cognitive Assessment (MoCA) ≤ 21) in PD ^15^. In contrast, Schumacher et al. found no statistically significant association between baseline αSyn-SAA positivity or kinetic parameters and motor, cognitive, or dopaminergic progression in sporadic, LRRK2, or GBA PD over seven years of follow-up ^16^, highlighting ongoing controversy and uncertainty regarding the prognostic utility of SAA kinetic measures. In addition, the predictive value of TTT, either alone or in combination with other CSF biomarker panels, has not yet been examined.

Therefore, the present study aimed to evaluate the association between baseline TTT and CD in PD in an updated PPMI cohort, quantify the independent predictive value of TTT, and determine whether TTT enhances predictive performance beyond a CSF biomarker panel.

## Methods

### Data source and preprocessing

Data used in this study were obtained on Nov 15, 2026, from the Parkinson’s Progression Markers Initiative (PPMI) ^17^ database (www.ppmi-info.org/access-data-specimens/download-data), RRID: SCR_006431. PPMI was approved by the institutional review board or ethics committee at each participating site, and all participants provided written informed consent before enrolment. The present study is a secondary analysis of de-identified data and was conducted in accordance with the PPMI Data Use Agreement.

Two complementary analyses were undertaken. A flow diagram detailing cohort derivation and exclusion criteria for each analysis is provided in Figure 1. For Analysis 1, SAA kinetic parameters were processed separately for 24-hour and 150-hour assays by averaging replicates, retaining the most recent baseline record, and including only valid SAA-positive participants. TTT was dichotomized into fast and slow groups using the assay-specific lowest quartile cutoff ^15^. These SAA data were merged with demographic and clinical variables, and the final analytic cohort was restricted to PD participants, including sporadic and monogenic PD cases.

**Figure 1.**
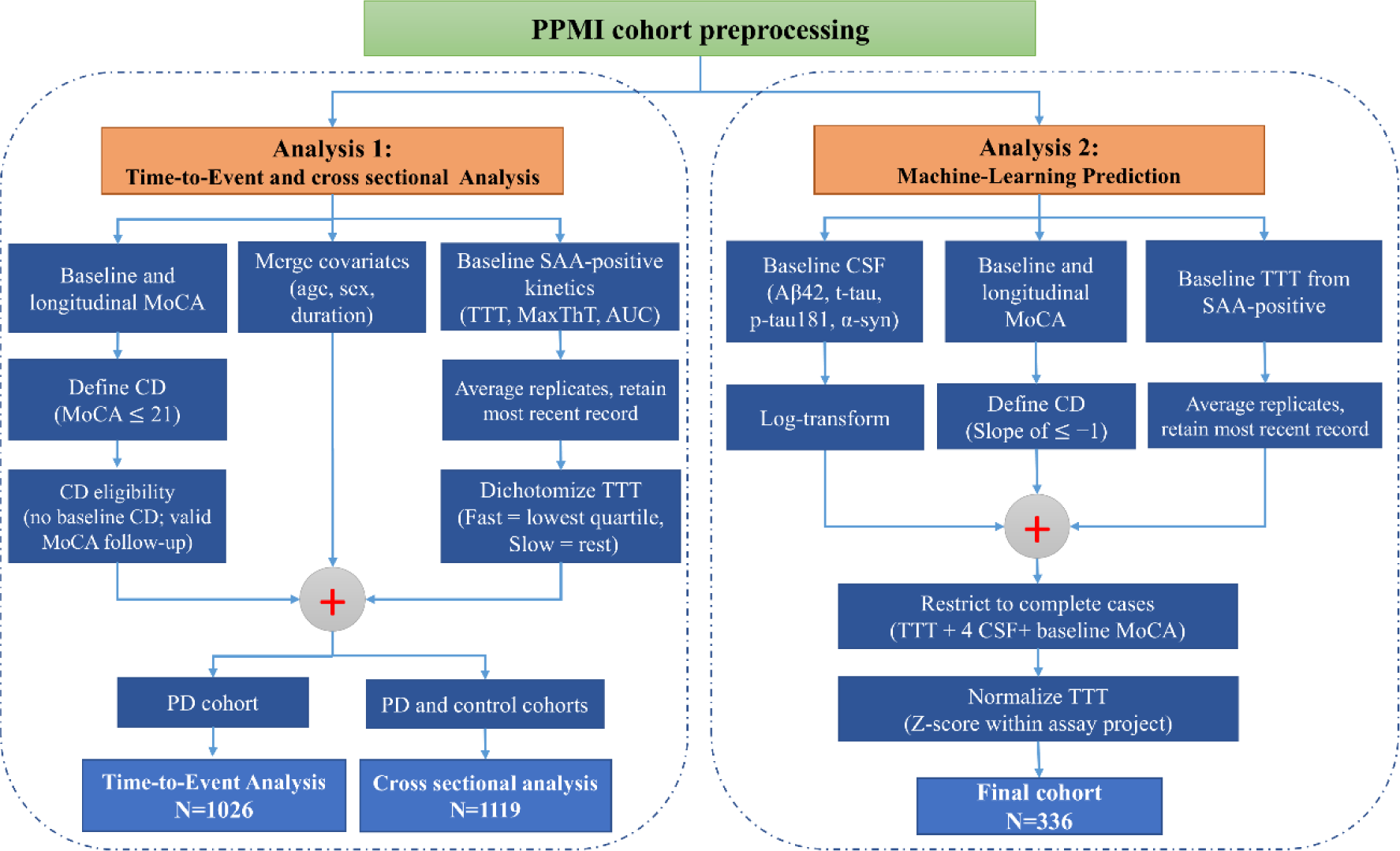
PPMI cohort preprocessing workflow. Overview of preprocessing steps for two analyses: Analysis 1 included cross-sectional and time-to-event analyses. Analysis 2 included machine-learning prediction models.

For Analysis 2, baseline CSF biomarkers, baseline and longitudinal MoCA scores, and baseline TTT values were extracted. Replicate TTT values were averaged, invalid or duplicate records were removed, and the cohort was restricted to SAA-positive participants with complete baseline TTT, CSF biomarkers, and MoCA. Longitudinal MoCA scores were used to define CD outcomes, and TTT values were z-score standardized within each assay project before combining protocols for cross-platform comparability.

### Outcome definition

Two complementary definitions of CD were used. MoCA scale was used to assess cognitive outcomes. In Analysis 1, the cognitive outcome was defined as reaching a MoCA ≤ 21 during follow-up, which allowed direct comparison with the previous study ^15^. In Analysis 2, we sought to model longitudinal cognitive worsening at the individual level rather than relying solely on a single MoCA threshold. For each participant, an individualized annualized rate of MoCA change was estimated using ordinary least-squares (OLS) linear regression of MoCA score on time (years from baseline), incorporating the baseline score and all available post-baseline assessments. Participants were required to have a baseline and at least two post-baseline MoCA assessments to allow reliable slope estimation. Participants with an estimated slope of ≤ −1 point per year were classified as cognitive progressors. This threshold was informed by prior longitudinal evidence indicating that the mean annual decrease in CD in PD ranges from approximately 0.3 to 1 point per year, depending on assessment scales and disease status ^18–20^.

### Statistical analysis

All analyses were performed in Python 3.13 using pandas (v2.2.3), NumPy (v2.4.6), SciPy (v1.16.3), scikit-learn (v1.6.1), statsmodels (v0.15.0), and lifelines (v0.30.3). For Analysis 1, time-to-event analysis was performed using Cox proportional hazards regression models to evaluate whether baseline TTT, classified into fast and slow groups based on assay-specific quartiles, was associated with subsequent CD events in PD patients. Follow-up time was calculated from baseline to the first CD event, while participants without CD were censored at their last available MoCA assessment. Kaplan–Meier curves were used to visualize CD-free survival stratified by TTT groups. Cox proportional hazards regression models were fitted to estimate hazard ratios (HRs), 95% confidence intervals (CIs), and p-values for the association between baseline SAA kinetic groups and risk of CD. Models were adjusted for baseline age, sex, and disease duration. The proportional hazards assumption was assessed using Schoenfeld residual-based tests. Four primary Cox comparisons were pre-specified — the overall PPMI cohort, the Amprion 24-hour assay subgroup, the Amprion 150-hour assay subgroup, and the sporadic PD subgroup — and a Bonferroni-corrected significance threshold of p < 0.0125 was applied to account for multiplicity.

For Analysis 2, three supervised machine-learning classifiers, including logistic regression (LR), elastic-net logistic regression (EN-LR), and a linear support vector machine (SVM), were used to develop prediction models for CD in PD. Class-weight balancing was applied to address outcome imbalance. The CSF biomarker features were log-transformed using *log*(1 + *x*) to reduce skewness and were summarized as median [Q1, Q3]. TTT was standardized within the assay project using project-specific z-score transformation before analysis. Differences in CSF biomarkers between participants with and without CD were assessed using the Mann–Whitney U test. Collinearity between TTT and the CSF biomarkers was assessed using pairwise Pearson correlation coefficients and variance inflation factors to determine whether TTT captured independent information relative to the established biomarker panel. Model performance was evaluated using stratified 5-fold cross-validation repeated 10 times, yielding 50 evaluation splits (random seed = 42). All preprocessing steps were fitted within the training folds and then applied to the corresponding validation folds to avoid data leakage. The primary performance metric was the area under the receiver operating characteristic curve (ROC-AUC). Model calibration was additionally assessed using the Brier score.

Model performance was evaluated across three prespecified feature sets: TTT alone, CSF biomarkers only, and the combined CSF + TTT feature set. The incremental predictive value of TTT beyond CSF biomarkers was assessed using two complementary approaches: 1) The CSF-only and the combined CSF + TTT models were compared within each of the 50 cross-validation splits, with pre-split differences in ROC-AUC gain and Brier score used to characterise the distribution of incremental gain. 2) Permutation-based feature importance analysis was performed within the combined model by randomly permuting TTT values in each validation fold 100 times while holding all other predictors fixed. The contribution of TTT was quantified as the mean decrease in ROC-AUC and the mean increase in Brier score following permutation, averaged across all folds and permutation iterations.

## Results

In the updated PPMI dataset, baseline SAA kinetic data were available for 1119 SAA-positive participants with PD (24 h assay, n = 719; 150 h assay, n = 490; 90 tested with both), compared with 903 in the previous report (Table S1, Supplementary Material) ^15^. At baseline, across both assay protocols, sporadic PD participants showed faster seeding kinetics than healthy controls. Among genetic subgroups, SNCA-associated PD showed the most prominent seeding profile, characterised by the shortest TTT and highest AUC values, whereas LRRK2-associated PD showed comparatively slower kinetics. The comprehensive baseline comparisons of αSyn-SAA kinetic measures among different PD subgroups were summarised in Table S1 in Supplementary Material.

For the time-to-event analysis, after excluding participants with missing MoCA at baseline, or who met the CD criterion (MoCA ≤ 21) at baseline and applying follow-up requirements, 1026 participants (153 events) were included, compared with 824 (113 events) previously, with follow-up extending to 15 years (previously 13 years) ^15^. The comparison of Cox proportional hazards models across four cohorts—the whole PPMI cohort, 24-hour assay cohort, 150-hour assay cohort, and sporadic PD-only cohorts—before and after PPMI expansion is presented in Table 1. Fast TTT was nominally associated with CD in PD across the whole PPMI cohort (HR 1.44, 95% CI 1.02– 2.03, p = 0.04) but showed an attenuated effect compared with the previous findings (HR 2.36, 95% CI 1.60–3.46, p < 0.0001). A weaker association between fast TTT and CD was also present in assay-specific analyses. The relationship between fast TTT and CD was not evident in the Amprion 24-hour cohort (HR 1.33, 95% CI 0.81–2.19, p = 0.25) but was present in the Amprion 150-hour cohort (HR 1.75, 95% CI 1.15–2.67, p = 0.009). In the sporadic PD-only subgroup, the point estimate was in the same direction as previously reported but did not reach statistical significance (HR 1.42, 95% CI 0.94–2.14, p = 0.10). After Bonferroni correction for four prespecified comparisons (corrected threshold p < 0.0125), none of the associations remained statistically significant. Kaplan-Meier curves stratified by baseline TTT groups are shown in Figure S1 in the Supplementary Material.

**Table 1:** Attenuated associations between fast TTT and cognitive decline in the expanded PPMI cohort.

| **Analysis** | **Results with updated PPMI** |  |  | **Previous reports<sup>15</sup>** |  |  |
|  | **event rate** | **HR (95% CI)** | **P-Value** | **event rate** | **HR (95% CI)** | **P-Value** |
|---|---|---|---|---|---|---|
| **Whole PPMI cohort** | 153/1026 (15%) | 1.44 (1.02–2.03) | 0.04 | 113/824 (14%) | 2.36 (1.60–3.46) | <0.0001 |
| **PPMI Amprion 24 h assay cohort** | 70/64 2 (11%) | 1.33 (0.81–2.19) | 0.25 | 31/387 (8%) | 2.14 (1.04–4.41) | 0.04 |
| **PPMI Amprion 150 h assay cohort** | 104/452 (23%) | 1.75 (1.15–2.67) | 0.009 | 82/437 (19%) | 2.44 (1.54–3.86) | 0.0001 |
| **Whole PPMI cohort - sporadic PD only** | 109/834 (13%) | 1.42 (0.94–2.14) | 0.1 | 73/641 (11%) | 1.92 (1.17–3.16) | 0.01 |

**Abbreviations:** PPMI: Parkinson’s Progression Markers Initiative; PD: Parkinson’s disease; SAA: seed amplification assay; TTT: time to threshold; HR: hazard ratio; CI: confidence interval.

In Analysis 2, a total of 336 PD patients were included, comprising 35 (10.4%) cognitive progressors and 301 non-progressors. At baseline, cognitive progressors had significantly lower Aβ42 levels and higher p-tau181 and t-tau levels than non-progressors. Total α-syn and normalized TTT did not differ significantly between the two groups (Table 2). The demographic characteristics of these patients are presented in Table S2 in the Supplementary Material. The variance inflation factor (VIF) for TTT was 1.02, and TTT showed weak positive correlations with Aβ42 (r = 0.16), p-tau181 (r = 0.10), t-tau (r = 0.08), and α-syn (r = 0.06), indicating limited collinearity with these CSF biomarkers.

**Table 2:** Baseline CSF biomarker and TTT characteristics in cognitive progressors and non-progressors among PD patients.

|  | **Overall<br>(n=336)** | **Non-progressor<br>(n=301)** | **Cognitive progressor<br>(n=35)** | **P-Value**<sup>b</sup> |
|---|---|---|---|---|
| Aβ42 (pg/mL) | 836.50 [651.27, 1044.25] | 852.90 [672.50, 1057.00] | 637.20 [491.25, 833.50] | 0.0001<sup>*</sup> |
| p-tau181 (pg/mL) | 12.86 [10.82, 15.92] | 12.71 [10.60, 15.54] | 15.15 [12.49, 24.15] | 0.0003<sup>*</sup> |
| t-tau (pg/mL) | 154.85 [128.82, 191.60] | 152.60 [126.60, 188.30] | 172.30 [151.40, 252.85] | 0.0005<sup>*</sup> |
| α-syn (pg/mL) | 1401.40 [1090.58, 1745.65] | 1410.60 [1097.30, 1720.30] | 1311.20 [1074.05, 1897.55] | 0.9941 |
| Normalized TTT<sup>a</sup> | -0.24 [-0.67, 0.41] | -0.28 [-0.68, 0.39] | -0.03 [-0.51, 0.69] | 0.1884 |

**Abbreviations:** Aβ42: amyloid-β1–42; p-tau181: phosphorylated tau 181; t-tau: total tau; α-syn: α-synuclein; TTT: time to threshold,
<sup>a</sup> TTT values were standardized using z-score normalization separately within each project (projects 155 and 237) to account for project-specific differences in scale.
<sup>b</sup> Continuous variables were reported as median (interquartile range, IQR); two groups were compared using the Mann–Whitney U test.
\* Indicates statistical significance (P < 0.05)

The linear SVM was selected as the primary model as it achieved the lowest Brier score, suggesting better overall probabilistic prediction performance. The results of the other two classifiers are reported in Figure S2 in the Supplementary Material. Using the linear SVM analysis, TTT alone showed limited predictive performance for CD (ROC-AUC = 0.568; 95% CI: 0.537–0.598), whereas the CSF biomarker panel achieved a ROC-AUC of 0.821 (95% CI: 0.802–0.841). Adding TTT to the CSF panel resulted in only a small increase in ROC-AUC to 0.831 (95% CI: 0.812– 0.850) (Figure 2A). Calibration performance was also similar between the CSF-only and CSF + TTT models, with Brier scores of 0.073 and 0.072, respectively, while TTT alone had a higher Brier score of 0.094 (Figure 2B). Across the 50 cross-validation splits (Figure 3A–B), adding TTT to the CSF biomarker panel resulted in only marginal changes in performance, with a mean ROC-AUC increase of 0.0097 and a mean Brier score decrease of 0.0011, indicating negligible incremental predictive value beyond the CSF biomarkers alone. Permutation-based importance analysis (Figure 3C-D) was concordant with the paired model comparison. After randomly permuting TTT, mean ROC-AUC decreased by 0.0117, and mean Brier score increased by 0.0020. Notably, the distributions of both metrics spanned zero across folds, with several splits showing no performance degradation or marginal improvement after permutation, further indicating that TTT carries only a limited predictive signal within the combined model.

**Figure 2.**
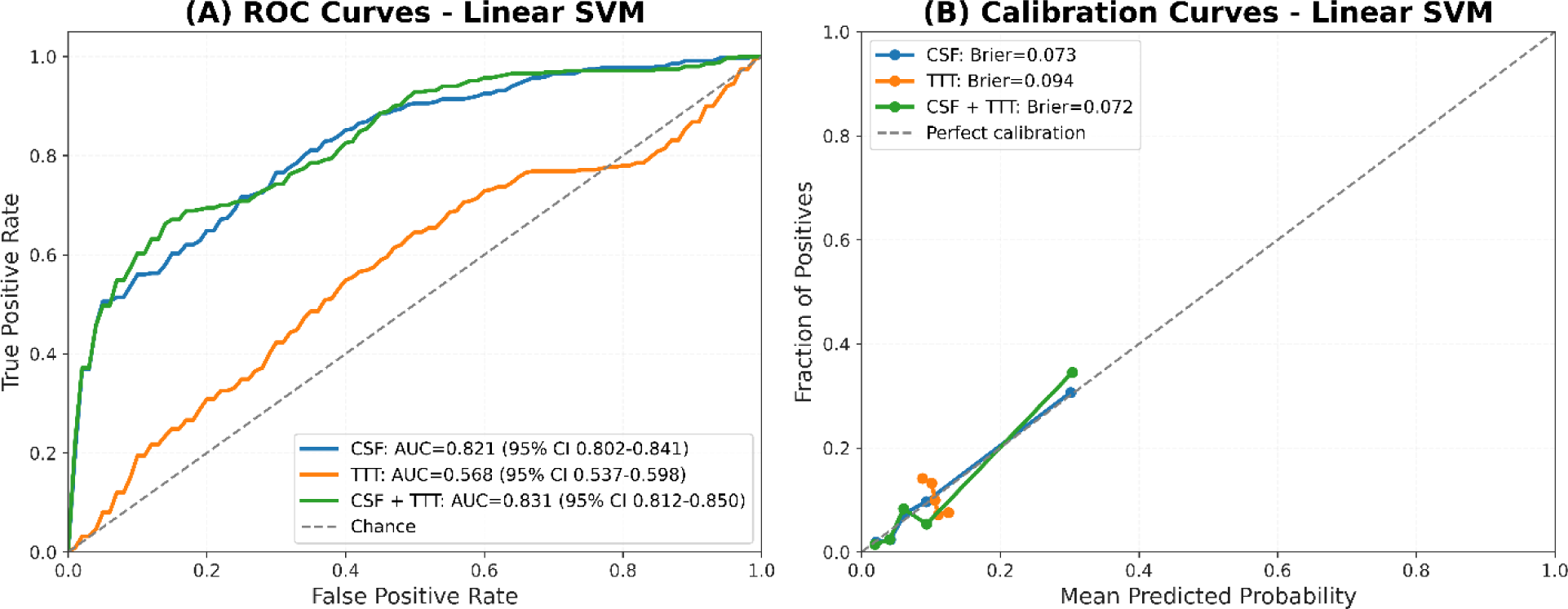
Linear SVM classification performance for predicting CD across three feature sets. CSF biomarkers alone (blue), TTT alone (orange), and CSF + TTT combined (green). (A) Mean receiver operating characteristic (ROC) curves with corresponding AUC values. (B) shows mean calibration curves with Brier scores, where the dashed line represents perfect calibration. The reported ROC-AUC represents the mean ROC-AUC across 10 repeats of 5-fold cross-validation (50 folds total). The 95% CI was estimated by bootstrapping the fold-level ROC-AUC values (2000 replicates). Calibration curves and Brier scores were calculated using pooled out-of-fold predicted probabilities from all repeats and folds.

**Figure 3.**
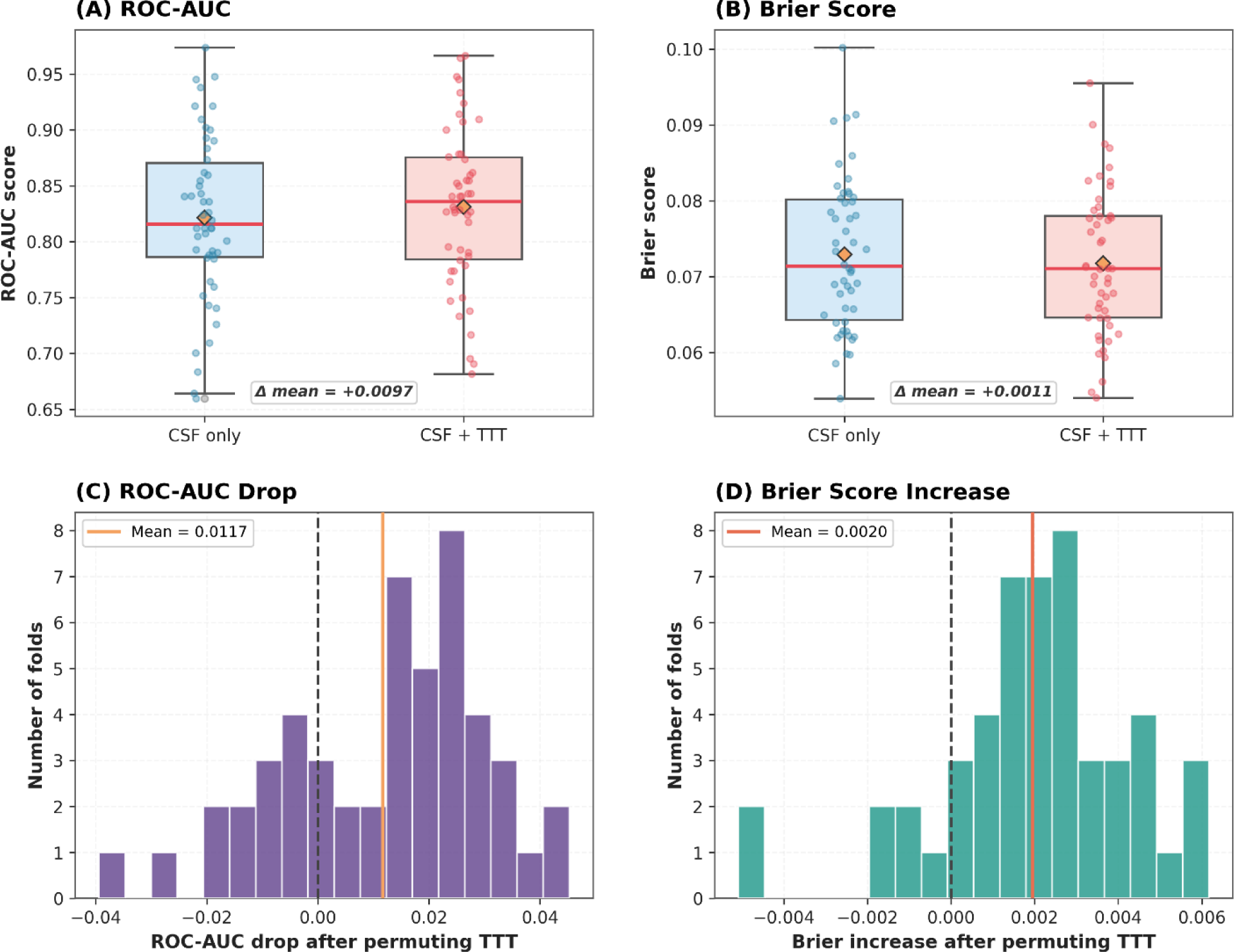
Paired comparison and permutation-based feature importance analysis of linear SVM performance. (A) shows the distribution of ROC-AUC scores and (B) shows the distribution of Brier scores for CSF-only and CSF + TTT models across 50 cross-validation splits. Orange diamonds indicate mean values. (C) shows the distribution of ROC-AUC drop across cross-validation folds after randomly permuting TTT 100 times per fold. (D) shows the corresponding distribution of Brier score increase. The dashed red lines indicate zero change, and the solid lines indicate the observed means.

## Discussion

To our knowledge, this is the first study to comprehensively quantify the predictive value of αSyn-SAA kinetic parameter TTT and its incremental contribution beyond a conventional CSF biomarker panel for predicting CD in PD using a machine learning-based framework. We also developed a four-biomarker CSF panel comprising Aβ42, t-tau, p-tau181, and α-syn, which achieved robust discriminative performance for predicting CD without demographic, clinical, imaging, or genetic variables, suggesting that a purely biofluid-based prognostic model is feasible in PD.

In Analysis 1, using the updated PPMI dataset with larger sample sizes, the association between baseline fast TTT and subsequent CD was attenuated compared with the previous study ^15^. This weaker association may reflect regression toward the mean in a larger and more heterogeneous sample, as well as the inclusion of participants with longer follow-up, which may have introduced greater variability in disease trajectories. The discrepancy between cross-sectional associations and longitudinal predictive value suggests that, although TTT may reflect baseline severity of α-syn pathology or specific PD subtype—for example, SNCA-associated PD showed the most prominent seeding profile, characterized by the fastest TTT in our study and in the previous study ^15^—its ability to forecast future cognitive trajectories is limited by substantial inter-individual variability in seeding kinetics.

In Analysis 2, when cognitive progression was defined using a stricter longitudinal criterion—an individual-level MoCA decline of ≤ −1 point per year estimated from repeated MoCA measurements over time—TTT alone showed limited predictive value, with a ROC-AUC of 0.568. Adding TTT to CSF biomarkers resulted in only a marginal improvement in model performance, with a ROC-AUC increase of 0.01, and permutation importance analysis showed minimal contribution from TTT. These findings suggest TTT has limited clinical utility as either a standalone or additive biomarker for predicting CD in PD. This is also consistent with Schumacher et al.^16^, who reported no statistically significant association between baseline αSyn-SAA kinetic parameters and motor, cognitive, or dopaminergic progression in PD over seven years of follow-up. Several biological and methodological factors may explain the limited prognostic utility of TTT. From a biological standpoint, CSF might contain factors such as lipoproteins that can inhibit α-syn aggregation and directly affect SAA kinetic parameters, introducing variability unrelated to the underlying seed burden ^21^. CD in PD is a multifactorial process possibly driven not only by α-syn pathology but also by other Alzheimer’s disease (AD) pathology, including amyloid, tau deposition, and cholinergic degeneration. In the current study, baseline Aβ42, t-tau, and p-tau181 levels differed significantly in PD patients with cognitive progression, whereas TTT did not, suggesting that AD pathology may have a stronger and more direct influence on cognitive trajectories than α-syn seeding kinetics. From a methodological perspective, the αSyn-SAA is fundamentally a qualitative diagnostic assay, and the quantitative interpretation of the kinetic parameters of αSyn-SAA remains challenging. Consistent with prior studies ^13^ ^22^, we observed substantial overlap in TTT distributions at the group level, which makes it difficult to apply TTT precisely at the individual level and to harmonize it across assay-specific analyses. Although TTT showed limited predictive value, our findings remain clinically meaningful, as they could help inform clinicians and researchers that the utility of TTT may be better explored in other contexts rather than cognitive prognostication alone. Future studies should explore whether combining TTT with emerging quantitative SAA approaches, such as endpoint dilution assays or seeding amplification immunoassays ^23^ ^24^, may yield more robust prognostic measures, and whether longitudinal SAA assessments, rather than single baseline measurements, may better capture the dynamic relationship between α-syn seeding and clinical progression.

In analysis 2, we developed a prediction model based on only a four-CSF biomarker panel, including Aβ42, t-tau, p-tau181, and α-syn, which demonstrated robust discriminative ability for predicting cognitive progression in PD patients. Our finding was consistent with previous studies in which lower CSF Aβ42 or higher tau-related measures predicted subsequent cognitive deterioration in PD ^9^ ^25^. The parsimonious CSF biomarker panel may facilitate patient selection for clinical trials. A pre-screening tool based on only four biomarkers would be more objective and less time-consuming than MoCA or other psychological assessments to identify a homogeneous subgroup of PD patients with CD. Additionally, the parsimonious CSF biomarker panel can serve as a risk stratification tool, which could improve medical resource allocation and facilitate earlier interventions, including multidisciplinary management, for PD patients at increased risk of CD. From methodological viewpoints, two complementary definitions of CD were used, which allow us to evaluate the association between baseline TTT and CD more comprehensively. Notably, we firstly proposed the use of an individual-level MoCA slope threshold to define CD, which is stricter than the traditional cut-off via a single MoCA score.^15^ Furthermore, we offer robust findings by showing consistent performance of the prediction models across repeated cross-validation folds rather than a single prediction model.

Several limitations of this study warrant acknowledgement. First, all analyses were conducted within the PPMI cohort, and the prediction model underwent internal but not external validation. Although PPMI represents one of the largest available sources of CSF αSyn-SAA data with longitudinal cognitive follow-up, the transportability of the prognostic model to other populations and independent replication will be necessary before clinical application can be considered. Second, TTT values were derived from two assay protocols with different numeric scales. Although z-score standardization within the assay project was applied to mitigate scale differences, residual inter-protocol variability cannot be excluded, and whether the prediction model performs comparably within each assay subgroup separately was not formally assessed.

In conclusion, this study demonstrates that baseline αSyn-SAA TTT has limited standalone and additive predictive value for CD in PD. A parsimonious panel of four CSF biomarkers, Aβ42, t-tau, p-tau181, and α-syn, showed robust discriminative ability. These findings suggest that the utilization of TTT may be better suited to specific contexts, such as certain genetic forms of PD or use in combination with emerging quantitative SAA methodologies. They also highlight the potential for a purely biofluid-based prognostic model in PD with stable performance.

## Author Contributions

M.Z. and X.D. had full access to all the data in the study and took responsibility for the integrity of the data and the accuracy of the data analysis.

Concept and design: M.Z., S.E.S., X.D.

Acquisition, analysis, or interpretation of data: M.Z., S.E.S., X.D.

Drafting of the manuscript: M.Z., X.D.

Critical revision of the manuscript for important intellectual content: All authors.

Statistical analysis: M.Z., S.E.S., X.D.

Obtained funding: S.E.S., X.D.

Administrative, technical, or material support: S.E.S., X.D.

Supervision: S.E.S., X.D.

## Data sharing statement

Data used in the preparation of this article were obtained on [2026-11-15] from the Parkinson’s Progression Markers Initiative (PPMI) database (www.ppmi-info.org/access-data-specimens/download-data), RRID:SCR_006431. For up-to-date information on the study, visit www.ppmi-info.org. This analysis used data openly available from PPMI. PPMI data are available to qualified researchers upon application through the PPMI website and are subject to the PPMI Data Use Agreement; the authors cannot redistribute individual-level data.

## Data Availability

Data used in the preparation of this article were obtained on [2026-11-15] from the Parkinson Progression Markers Initiative (PPMI) database (www.ppmi-info.org/access-data-specimens/download-data), RRID:SCR_006431. For up-to-date information on the study, visit www.ppmi-info.org. This analysis used data openly available from PPMI. PPMI data are available to qualified researchers upon application through the PPMI website and are subject to the PPMI Data Use Agreement; the authors cannot redistribute individual-level data.

## Acknowledgments

PPMI – a public-private partnership – is funded by the Michael J. Fox Foundation for Parkinson’s Research and funding partners, including AbbVie, Alamar Biosciences, Aligning Science Across Parkinson’s (ASAP), Arrowhead Pharma, Arvinas, AskBio, BIAL, BioArctic, Biohaven, BlueRock Therapeutics, Bristol Myers Squibb, Calico Labs, Capsida Biotherapeutics, Critical Path Institute, DaCapo Brainscience, Denali, Edmond J. Safra Foundation, Eli Lilly, Gain Therapeutics, GE Healthcare, Genentech, GSK, Insitro, Johnson & Johnson Innovative Medicine, Lundbeck, Merck, Neumora, Neuron23, Novartis, Olink, Regeneron, Roche, Sanofi, Tenvie, UCB, Vanqua Bio, Voyager Therapeutics, and The Weston Family Foundation. We thank the PPMI participants and study teams for their contributions.

OpenAI ChatGPT was used for language editing and stylistic refinement of the manuscript. All AI-assisted revisions were reviewed and verified by the authors, who take full responsibility for the final content.

## Reference

1. Deng X, Ning Y, Saffari SE, et al. Identifying clinical features and blood biomarkers associated with mild cognitive impairment in Parkinson disease using machine learning. European journal of neurology 2023;30(6):1658–66. doi: 10.1111/ene.15785

2. Aarsland D, Creese B, Politis M, et al. Cognitive decline in Parkinson disease. Nature Reviews Neurology 2017;13(4):217–31. doi: 10.1038/nrneurol.2017.27

3. Oikonomou P, Akhoundi FH, Olfati N, et al. Characteristics and mechanisms of cognitive impairment in Parkinson disease. Nature Reviews Neurology 2026;22(2):90–109. doi: 10.1038/s41582-025-01163-x

4. Aarsland D, Batzu L, Halliday GM, et al. Parkinson disease-associated cognitive impairment. Nature Reviews Disease Primers 2021;7(1):47–47. doi: 10.1038/s41572-021-00280-3

5. Gibson LL, Weintraub D, Lemmen R, et al. Risk of Dementia in Parkinson’s Disease: A Systematic Review and Meta-Analysis. Movement Disorders 2024;39(10):1697–709. doi: 10.1002/mds.29918

6. Aamodt WW, Kluger BM, Mirham M, et al. Caregiver Burden in Parkinson Disease: A Scoping Review of the Literature from 2017-2022. Journal of Geriatric Psychiatry and Neurology 2024;37(2):96–113. doi: 10.1177/08919887231195219

7. Mantovani E, Martini A, Dinoto A, et al. Biomarkers for cognitive impairment in alpha-synucleinopathies: an overview of systematic reviews and meta-analyses. npj Parkinson’s Disease 2024;10(1):211-11. doi: 10.1038/s41531-024-00823-x

8. Hlavnička J, Mana J, Bezdicek O, et al. Four questions to predict cognitive decline in de novo Parkinson’s disease. npj Parkinson’s Disease 2025;11(1):91–91. doi: 10.1038/s41531-025-00958-5

9. Siderowf A, Xie SX, Hurtig H, et al. CSF amyloid β 1-42 predicts cognitive decline in Parkinson disease. Neurology 2010;75(12):1055–61. doi: 10.1212/WNL.0b013e3181f39a78

10. Rissardo JP, Fornari Caprara AL. Alpha-Synuclein Seed Amplification Assays in Parkinson’s Disease: A Systematic Review and Network Meta-Analysis. Clinics and Practice 2025;15(6):107–07. doi: 10.3390/clinpract15060107

11. Siderowf A, Concha-Marambio L, Lafontant D-E, et al. Assessment of heterogeneity among participants in the Parkinson’s Progression Markers Initiative cohort using н╠-synuclein seed amplification: a cross-sectional study. The Lancet Neurology 2023;22(5):407–17. doi: 10.1016/S1474-4422(23)00109-6

12. Groveman BR, Orrù CD, Hughson AG, et al. Rapid and ultra-sensitive quantitation of disease-associated α-synuclein seeds in brain and cerebrospinal fluid by αSyn RT-QuIC. Acta Neuropathologica Communications 2018;6(1):7–7. doi: 10.1186/s40478-018-0508-2

13. Brockmann K, Lerche S, Baiardi S, et al. CSF α-synuclein seed amplification kinetic profiles are associated with cognitive decline in Parkinson’s disease. npj Parkinson’s Disease 2024;10(1) doi: 10.1038/s41531-023-00627-5

14. Bräuer S, Rossi M, Sajapin J, et al. Kinetic parameters of alpha-synuclein seed amplification assay correlate with cognitive impairment in patients with Lewy body disorders. Acta Neuropathologica Communications 2023;11(1):162–62. doi: 10.1186/s40478-023-01653-3

15. Orrú CD, Vaughan DP, Vijiaratnam N, et al. Diagnostic and prognostic value of α-synuclein seed amplification assay kinetic measures in Parkinson’s disease: a longitudinal cohort study. The Lancet Neurology 2025;24(7):580–90. doi: 10.1016/S1474-4422(25)00157-7

16. Schumacher JG, Zhang X, Macklin EA, et al. Baseline α-synuclein seeding activity and disease progression in sporadic and genetic Parkinson’s disease in the PPMI cohort. eBioMedicine 2025;119 doi: 10.1016/j.ebiom.2025.105866

17. Marek K, Chowdhury S, Siderowf A, et al. The Parkinson’s progression markers initiative (PPMI) – establishing a PD biomarker cohort. Annals of Clinical and Translational Neurology 2018;5(12):1460–77. doi: 10.1002/acn3.644

18. Young CB, Cholerton B, Smith AM, et al. The Parkinson’s Disease Composite of Executive Functioning. Neurology 2024;103(2) doi: 10.1212/WNL.0000000000209609

19. Mohammadi R, Ng SYE, Tan JY, et al. Machine Learning for Early Detection of Cognitive Decline in Parkinson’s Disease Using Multimodal Biomarker and Clinical Data. Biomedicines 2024;12(12):2758–58. doi: 10.3390/biomedicines12122758

20. Mohammadi R, Ng SYE, Tan JY, et al. Machine learning integration of serial blood biomarkers enhances cognitive decline prediction in early ParkinsonБ─≥s disease. npj Parkinson’s Disease 2026;12(1):87-87. doi: 10.1038/s41531-026-01298-8

21. Bellomo G, Paciotti S, Concha-Marambio L, et al. Cerebrospinal fluid lipoproteins inhibit α-synuclein aggregation by interacting with oligomeric species in seed amplification assays. Molecular Neurodegeneration 2023;18(1):20–20. doi: 10.1186/s13024-023-00613-8

22. Grillo P, Riboldi GM, Pisani A, et al. Faster reaction times of CSF alpha-synuclein seed amplification assay predict the diffuse malignant subtype of Parkinson’s disease at 10-year follow-up. Journal of Parkinson’s disease 2026;16(2):233–45. doi: 10.1177/1877718X261417468

23. Brockmann K, Ticca A, Lerche S, et al. Quantification of cerebrospinal fluid α-synuclein seeds by endpoint dilution seed amplification assay in Parkinson’s disease. npj Parkinson’s Disease 2025;12(1):5-5. doi: 10.1038/s41531-025-01221-7

24. Abdi IY, Sudhakaran IP, Ghanem SS, et al. Quantitative measurements of α-synuclein seeds in CSF inform diagnosis of synucleinopathies. Journal of Parkinson’s Disease 2025;15(8):1412–30. doi: 10.1177/1877718X251379292

25. Liu C, Cholerton B, Shi M, et al. CSF tau and tau/Aβ42 predict cognitive decline in Parkinson’s disease. Parkinsonism & Related Disorders 2015;21(3):271–76. doi: 10.1016/j.parkreldis.2014.12.027

