## Supplementary Material for "Limited Predictive Value of α-Synuclein Seed Amplification Assay Time-to-Threshold for Cognitive Decline in Parkinson’s Disease"

**Figure S1.** Baseline TTT predicts cognitive decline in Parkinson's disease.

**Figure S2.** Classification performance of three models using the combined CSF biomarker and TTT feature set

**Table S1:** Baseline SAA kinetic parameters across PD subgroups and Controls.

**Table S2:** Baseline demographic characteristics in cognitive progressors and non-progressors among PD patients.

**Figure S1. Baseline TTT predicts cognitive decline in Parkinson's disease.**

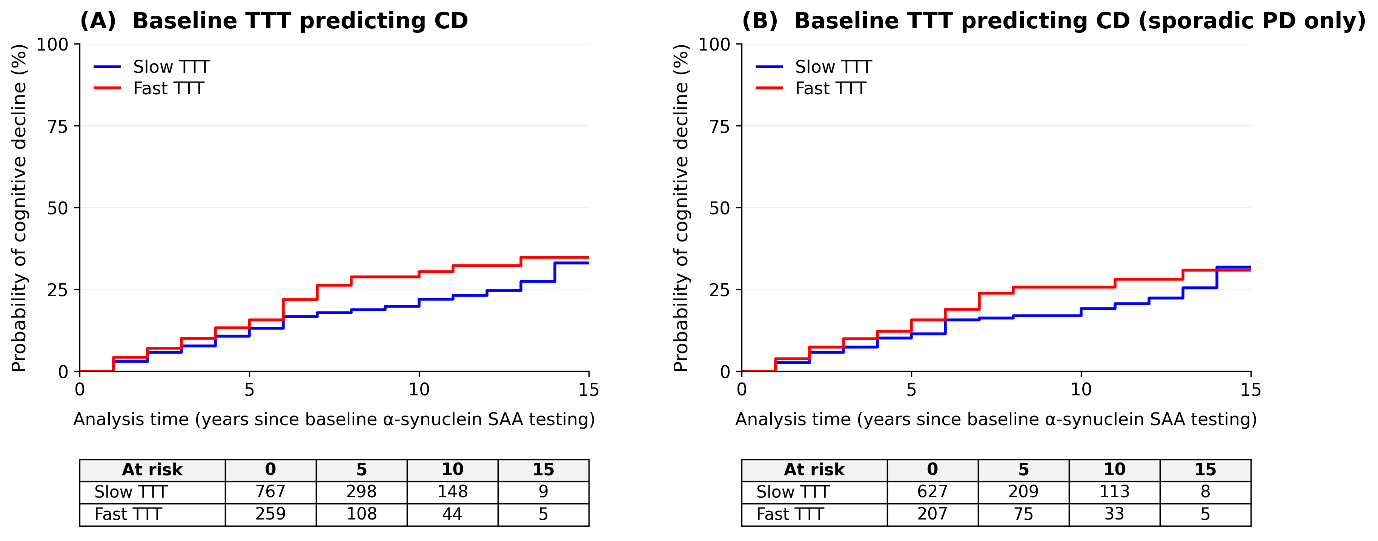

Kaplan–Meier curves show the cumulative probability of cognitive decline according to baseline α-synuclein SAA time-to-threshold (TTT) group. Fast TTT is shown in red and slow TTT in blue. Panel A includes all eligible SAA-positive participants with Parkinson's disease, while Panel B is restricted to those with sporadic Parkinson's disease only. Cognitive decline was defined as MoCA ≤21 during follow-up. Numbers at risk are shown below each plot at 0, 5, 10, and 15 years after baseline αSyn-SAA testing. Hazard ratios are reported for fast TTT versus slow TTT as the reference group. For comparison with the originally published figure, refer to Orrú et al. ^1^.

**Figure S2. Classification performance of three models using the combined CSF biomarker and TTT feature set.**

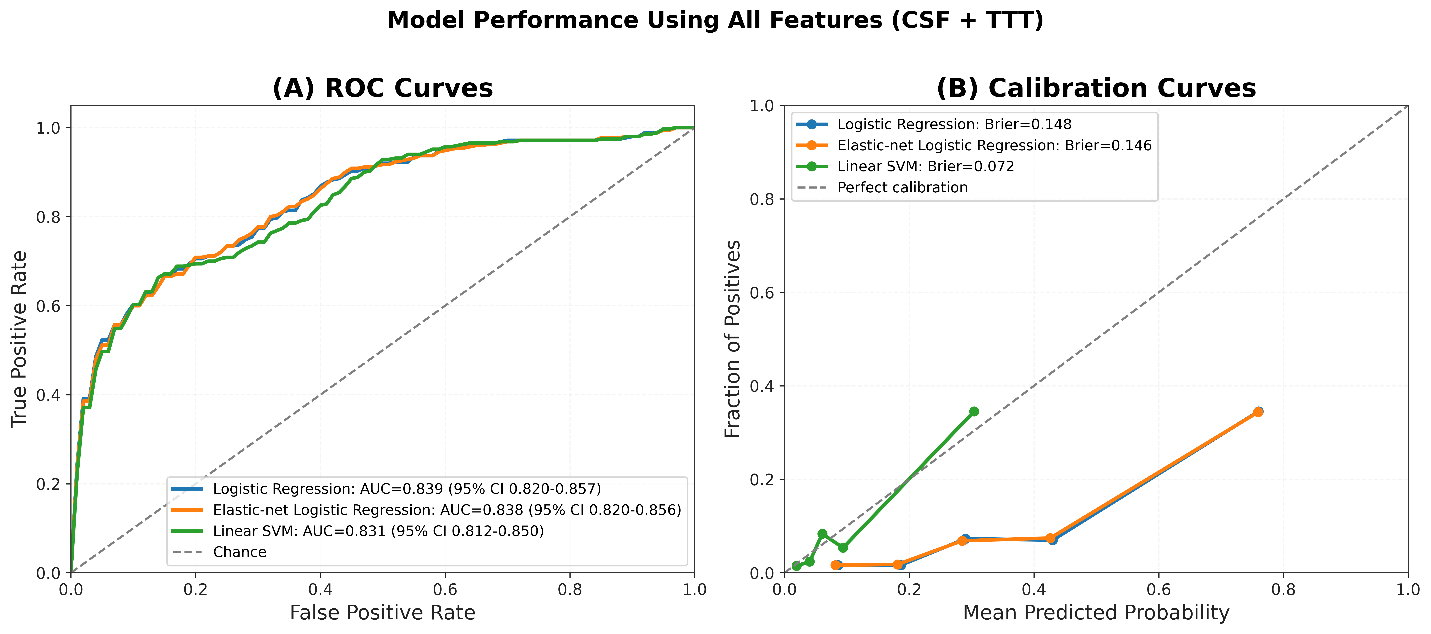

(A) Receiver operating characteristic (ROC) curves for logistic regression (blue), elastic-net logistic regression (orange), and linear support vector machine (green), with corresponding mean ROC-AUC values and 95% confidence intervals. ROC-AUC values were averaged across 10 repeats of 5-fold cross-validation (50 test folds), and 95% confidence intervals were estimated by bootstrapping the fold-level ROC-AUC values with 2000 replicates. (B) Calibration curves for the three models, with corresponding Brier scores. The dashed diagonal line represents perfect calibration. Calibration curves and Brier scores were calculated from pooled out-of-fold predicted probabilities across all repeats and folds.

**Table S1: Baseline SAA kinetic parameters across PD subgroups and Controls**

| **Variable** | **Sporadic PD** | **LRRK2-PD** | **GBA1-PD** | **SNCA-PD** | **PRKN-PD** | **Controls** |
| --- | --- | --- | --- | --- | --- | --- |
| **Amprion 24 h assay PPMI cohort** | | | | | | |
| Number of participants | **615** | **50** | **43** | **9** | **2^a^** | **18** |
| Mean MaxThT, value (SD) | 144377.7 (32012.5) | 151208.2 (33928.0) | 131290.9 (37529.5)* | 175794.4 (21725.1)* | 160226.5 (34393.4) | 140635.6 (26352.6) |
| Mean TTT, h (SD) | 10.8 (2.5)† | 11.1 (2.5) | 10.6 (2.8) | 11.2 (0.9) | 8.4 (0.7) | 12.1 (3.2)* |
| Mean AUC, value (SD) | 5235587114.4 (1497901000.9) | 5231530020.0 (1374739398.2) | 4765958302.3 (1727191800.8) | 6510592592.6 (993586122.4)* | 6815000000.0 (1766824143.9) | 4540475648.1 (1485827134.0) |
| **Amprion 150 h assay PPMI cohort** | | | | | | |
| Number of participants | **336** | **84** | **49** | **11** | **10** | **7** |
| Mean MaxThT, value (SD) | 84517.5 (25637.0) | 83239.6 (24127.7) | 89525.1 (22844.8) | 91649.8 (30839.4) | 70493.7 (25804.9) | 78991.2 (32407.4) |
| Mean TTT, h (SD) | 65.8 (11.2)† | 70.1 (14.4)*† | 64.5 (11.4)† | 54.3 (4.9)*† | 66.3 (14.4) | 83.9 (19.6)* |
| Mean AUC, value (SD) | 26255990.7 (3815932.5)† | 24447370.8 (4833881.0)*† | 26531343.3 (3886750.2)† | 30142730.3 (2398036.6)*† | 25694147.3 (4443572.2) | 20251696.7 (6294545.2)* |
| Abbreviations: MaxThT: Maximum Thioflavin T fluorescence; TTT: Time to threshold; AUC: Area under the curve; SD: Standard deviation.  Group comparisons for continuous variables were performed using linear regression adjusted for sex, baseline age, and disease duration. Comparisons involving controls were adjusted only for sex and baseline age. Statistical significance was defined as p<0.05. * denotes significant differences versus sporadic Parkinson’s disease, and daggers  ^†^ denote significant differences versus controls.  ^a^ PRKN-PD subgroup estimates in the Amprion 24-hour assay cohort should be interpreted with caution due to the very small sample size (n = 2); no formal comparison was performed.  Ninety participants with PD were tested with both assays at baseline and appear in both assay cohorts. | | | | | | |

**Table S2: Baseline demographic characteristics in cognitive progressors and non-progressors among PD patients**

| **Variable**^a^ | **Level** | **Overall**  **(n=336)** | **Non-progressor**  **(n=301)** | **Cognitive progressor**  **(n=35)** | **P-Value**^b^ |
| --- | --- | --- | --- | --- | --- |
| **Age** |  | 62.21 [54.95, 68.55] | 61.25 [54.35, 67.41] | 69.29 [63.44, 72.15] | <.001^*^ |
| **Disease duration**  **(years)** |  | 0.44 [0.23, 1.07] | 0.44 [0.23, 1.06] | 0.39 [0.19, 1.54] | .828 |
| **Education**  **(years)** |  | 16.00 [14.00, 18.00] | 16.00 [14.00, 18.00] | 16.00 [15.00, 18.00] | .281 |
| **Sex** | Female | 125 (37) | 114 (37) | 11 (31) | .574 |
|  | Male | 211 (62) | 187 (62) | 24 (68) |  |
| **Family history of PD** | Yes | 105 (31) | 98 (32) | 7 (20) | .185 |
|  | No | 231 (68) | 203 (67) | 28 (80) |  |
| **Race** | Non- White | 19 (5) | 15 (5) | 4 (11) | .124 |
|  | White | 316 (94) | 285 (95) | 31 (88) |  |
| Abbreviations: n: Number of participants; PD: Parkinson's disease.  ^a^ Categorical variable reported as frequency (%); continuous variables reported as median (interquartile range, IQR).  ^b^ Two groups were compared using Fisher's exact test and Mann–Whitney U test for categorical and continuous variables, respectively. * Indicates statistical significance (P < 0.05). | | | | | |

**eReferences**

1.	Orrú CD, Vaughan DP, Vijiaratnam N, et al. Diagnostic and prognostic value of α-synuclein seed amplification assay kinetic measures in Parkinson’s disease: a longitudinal cohort study. *Lancet Neurol*. 2025;24(7):580-590. doi:10.1016/S1474-4422(25)00157-7
